# Risk of Critical Illness in Older and Younger Adults at the Same Emergency Severity Index Level: A 5-Hospital Cohort Study

**DOI:** 10.64898/2026.12.14.26370480

**Authors:** Donald U. Apakama, Ethan E. Abbott, Xinran Zhuo, Lynne D. Richardson, R. Andrew Taylor, Maame Yaa A. B. Yiadom, Dana R. Sax, Girish N. Nadkarni, Kenrick Cato

## Abstract

**Study objective:** To test, at 5 hospitals, whether older adults have a higher risk of critical illness than younger adults at the same Emergency Severity Index (ESI) triage level, as single-hospital studies found.

**Methods:** This retrospective cohort included adults’ first emergency department visits, 2022 to 2024. The primary outcome, critical illness, was intensive care within 24 hours of arrival or early death. At each ESI level, we compared hospital-standardized risk between older (≥65 years) and younger (18 to 64 years) patients. At 80 years or older, we divided observed events by those expected at younger patients’ risk. Post hoc, we repeated the ESI 3 comparison with normal vital signs.

**Results:** Among 443,875 patients, critical illness at ESI 3 occurred in 0.95% of older and 0.39% of younger patients (risk ratio 2.47; 95% CI 2.21 to 2.76); younger ESI 2 risk was 3.50%. With normal vital signs, the ESI 3 risk ratio was 2.85 (CI 2.51 to 3.26). The observed-to-expected ratio was 1.88 (CI 1.77 to 2.00). Standardized deaths per 1,000 were 2.1 in ESI 3 patients aged 80 years or older and 1.3 in younger ESI 2 patients (risk ratio 1.64; CI 1.08 to 2.45).

**Conclusion:** ESI understates risk in older adults, who were more often critically ill than younger adults at the same level, even with normal vital signs. Post hoc, ESI 3 patients aged 80 years or older died at least as often as younger ESI 2 patients. Earlier reassessment of older ESI 3 patients should be considered.

## INTRODUCTION

### Background

Older adults account for up to a quarter of emergency department (ED) visits, and bring to triage features that make acuity hardest to judge: atypical presentations, cognitive impairment, and frailty.^1^ In most US EDs, a nurse first sorts patients by predicted acuity and resource needs using the Emergency Severity Index (ESI).^2^ This 5-level scale, from 1 (most urgent) to 5 (least urgent),^3^ relies on fixed vital sign thresholds.^4^ Most patients are assigned the middle level, ESI 3 (61.4% of 5.3 million visits in another health system),^3^ where risk varies widely.^5^

### Importance

Accuracy studies of ESI in older adults disagree. In two cohorts of patients aged 65 years or older, ESI level 1 identified fewer than half of those who needed an immediate lifesaving intervention.^6,7^ In the largest US study, undertriage (a less urgent level than the patient needed) was less common at 80 years or older than at 18 to 29 years.^3^ Even at the correct level, an older patient may carry more risk than a younger patient. Older adults often respond to illness with blunted physiology; the rise in respiratory rate that accompanies hypoxemia weakens after age 70.^8^

The added risk of older patients within an ESI level has been measured only at single hospitals.^9,10^ In 418,025 ED visits at one hospital (MIMIC-IV-ED) from 2011 to 2019, patients aged 80 years or older had 1.96 times the critical illness expected if their risk at each ESI level had equaled that of adults aged 18 to 64 years.^9^ One hospital’s estimate is insufficient to change triage protocols.

### Goals of This Investigation

We tested, at 5 hospitals, whether older adults have a higher risk of critical illness than younger adults at the same ESI level. Because ESI 2 patients may be seen before ESI 3 patients, we also compared the risk of older ESI 3 patients with that of younger ESI 2 patients. Post hoc, we tested whether the higher risk remains when triage vital signs are normal.

## METHODS

### Study Design and Setting

This retrospective cohort study used ED visits from January 2022 through December 2024 at 5 hospitals in one academic health system in New York City. The institutional review board approved the study (STUDY-25-00347) with a waiver of consent. The analysis plan and our departures from it were registered retrospectively on the Open Science Framework (https://osf.io/gzjf6).

### Selection of Participants

We included each adult patient’s first ED visit in the study period and excluded charts created in error and visits with a chief complaint of cardiac or respiratory arrest.

### Measurements

The triage nurse assigned ESI during routine care (either handbook edition; Supplement). We used the MIMIC-IV-ED study’s age bands: 18 to 64 years (younger), 65 to 74, 75 to 79, and 80 years or older.^9^ Older was defined as ≥65 years.

### Outcomes

The primary outcome was critical illness: intensive care within 24 hours of arrival, or early death (by the day after ED departure). Intensive care was defined by level of care, not unit, so patients receiving intensive care while boarding in the ED were counted. The health record gives a date of death without a time, so we counted deaths dated from arrival through the day after ED departure (admission or discharge); deaths outside the health record were missed. The outcome follows prior triage work^9^ and excludes ward admission, which an expert panel rejected as a triage outcome.^11^

### Primary Data Analysis

For each ESI level and age group, we estimated the risk of critical illness, directly standardized to the cohort’s hospital mix because risk differed among hospitals. We compared older with younger patients by risk difference and risk ratio. All 95% confidence intervals (CIs) came from 2,000 bootstrap resamples drawn within hospital.

To repeat the MIMIC-IV-ED study’s method, we calculated the events expected in older patients if they had the risk of younger patients at the same ESI level, and divided observed by expected events (observed-to-expected ratio).^9^ Before the analysis, we set an agreement rule: at 80 years or older, the ratio must lie between 1.57 and 2.45 (within a factor of 1.25 of that study’s 1.96), and its CI must lie above 1.

A planned index that expresses the comparison of older ESI 3 with younger ESI 2 patients as one number is in the Supplement.

We called first triage vital signs abnormal if any value met the ESI handbook’s danger-zone criteria (heart rate >100/min, respiratory rate >20/min, or oxygen saturation <92%),^4,12^ and normal otherwise. Patients with a missing value were excluded unless another value was abnormal. We did not adjust for patient characteristics, because the question was risk at the assigned triage level. A separately written script reproduced 5 main estimates (Supplement).

## RESULTS

### Characteristics of Study Subjects

The data query returned 444,898 first visits. We excluded 1,023 (219 charts created in error, 804 arrests), leaving 443,875 patients; 106,756 (24.1%) were older (Table 1). Separately, the query omitted, in error, 947 patients (0.2%) with no recorded race or ethnicity. Older patients were assigned ESI 2 twice as often as younger patients (34.0% vs 16.9%) but ESI 3 about as often (55.9% vs 58.7%).

**Table 1.** Characteristics of patients by age band. Values are number (column %).

| Characteristic | 18 to 64 y | 65 to 74 y | 75 to 79 y | 80 y or older |
|---|---|---|---|---|
| Patients | 337,119 | 51,294 | 19,708 | 35,754 |
| Female | 172,255 (51.1) | 27,112 (52.9) | 11,435 (58.0) | 21,278 (59.5) |
| **Hospital** |  |  |  |  |
| Hospital 1 | 42,090 (12.5) | 9,350 (18.2) | 3,816 (19.4) | 6,741 (18.9) |
| Hospital 2 | 76,132 (22.6) | 13,500 (26.3) | 5,167 (26.2) | 8,208 (23.0) |
| Hospital 3 | 66,553 (19.7) | 9,976 (19.4) | 3,691 (18.7) | 7,666 (21.4) |
| Hospital 4 | 77,393 (23.0) | 9,244 (18.0) | 3,334 (16.9) | 6,081 (17.0) |
| Hospital 5 | 74,951 (22.2) | 9,224 (18.0) | 3,700 (18.8) | 7,058 (19.7) |
| **Year of visit** |  |  |  |  |
| 2022 | 137,051 (40.7) | 21,813 (42.5) | 8,346 (42.3) | 15,674 (43.8) |
| 2023 | 105,999 (31.4) | 15,677 (30.6) | 6,015 (30.5) | 10,847 (30.3) |
| 2024 | 94,069 (27.9) | 13,804 (26.9) | 5,347 (27.1) | 9,233 (25.8) |
| **Arrival mode** |  |  |  |  |
| Ambulance | 94,203 (27.9) | 18,876 (36.8) | 8,709 (44.2) | 21,742 (60.8) |
| Walk-in | 232,241 (68.9) | 31,077 (60.6) | 10,548 (53.5) | 13,378 (37.4) |
| Other | 10,675 (3.2) | 1,341 (2.6) | 451 (2.3) | 634 (1.8) |
| **ESI level** |  |  |  |  |
| 1 | 1,824 (0.5) | 553 (1.1) | 248 (1.3) | 636 (1.8) |
| 2 | 56,902 (16.9) | 15,420 (30.1) | 6,802 (34.5) | 14,064 (39.3) |
| 3 | 197,974 (58.7) | 29,212 (57.0) | 11,128 (56.5) | 19,301 (54.0) |
| 4 | 75,072 (22.3) | 5,672 (11.1) | 1,414 (7.2) | 1,630 (4.6) |
| 5 | 5,347 (1.6) | 437 (0.9) | 116 (0.6) | 123 (0.3) |
| **Disposition** |  |  |  |  |
| Admitted | 36,141 (10.7) | 15,369 (30.0) | 7,333 (37.2) | 16,024 (44.8) |
| Left early or transferred out | 21,128 (6.3) | 3,117 (6.1) | 1,204 (6.1) | 2,166 (6.1) |
| Missing a triage vital sign, ESI 2 or 3 | 2,657 (1.0) | 335 (0.8) | 117 (0.7) | 261 (0.8) |

Hospitals are numbered in the order used in the Supplement. Missing vital sign: heart rate, respiratory rate, or oxygen saturation absent or implausible, without another abnormal value; percentage of ESI 2 and 3 patients in the band.

### Main Results

Critical illness occurred in 6,732 patients (1.5%). Of these, 93% received intensive care and 10% died; some had both. At ESI 3, the risk was 0.39% in younger patients, 0.95% in older patients, and 1.10% in patients aged 80 years or older (Table 2, Figure). The risk ratio for older versus younger patients was 1.23 at ESI 1, 1.77 at ESI 2, and 2.47 (95% CI 2.21 to 2.76) at ESI 3; the risk difference was 93, 27, and 5.7 per 1,000 patients. Thus the relative difference was largest, and the absolute difference smallest, at ESI 3.

**Table 2.** Critical illness by ESI level and age group, with observed to expected events at 80 years or older.

| ESI level | Age group | Patients | Events | Crude risk, % | Standardized risk, % (95% CI) | Risk difference per 1,000 vs 18 to 64 (95% CI) | Risk ratio vs 18 to 64 (95% CI) | Observed to expected, this study (95% CI) | Observed to expected, earlier study |
|---|---|---|---|---|---|---|---|---|---|
| 1 | 18 to 64 | 1,824 | 574 | 31.47 | 39.70 (36.18 to 43.20) | Reference | Reference |  |  |
| 1 | 65 or older | 1,437 | 609 | 42.38 | 49.00 (45.89 to 52.18) | 93.0 (44.8 to 138.6) | 1.23 (1.11 to 1.38) |  |  |
| 1 | 80 or older | 636 | 268 | 42.14 | 46.29 (41.59 to 51.14) | 65.9 (6.5 to 126.2) | 1.17 (1.02 to 1.34) | 1.34 (1.19 to 1.50) | 1.64 |
| 2 | 18 to 64 | 56,902 | 1,892 | 3.33 | 3.50 (3.34 to 3.66) | Reference | Reference |  |  |
| 2 | 65 or older | 36,286 | 2,228 | 6.14 | 6.20 (5.95 to 6.45) | 27.0 (24.0 to 30.1) | 1.77 (1.67 to 1.89) |  |  |
| 2 | 80 or older | 14,064 | 887 | 6.31 | 6.42 (6.02 to 6.83) | 29.3 (24.8 to 33.8) | 1.84 (1.69 to 1.99) | 1.90 (1.75 to 2.05) | 2.03 |
| 3 | 18 to 64 | 197,974 | 759 | 0.38 | 0.39 (0.36 to 0.41) | Reference | Reference |  |  |
| 3 | 65 or older | 59,641 | 644 | 1.08 | 0.95 (0.88 to 1.03) | 5.7 (4.9 to 6.5) | 2.47 (2.21 to 2.76) |  |  |
| 3 | 80 or older | 19,301 | 241 | 1.25 | 1.10 (0.96 to 1.25) | 7.2 (5.7 to 8.7) | 2.86 (2.45 to 3.31) | 3.26 (2.81 to 3.74) | 3.54 |
| All | 80 or older | 35,754 |  |  |  |  |  | 1.88 (1.77 to 2.00) | 1.96 |

Standardized risk is directly standardized to the cohort’s distribution across the 5 hospitals. Crude risk is events divided by patients; the two differ where an age group is concentrated in a hospital with higher or lower risk. Observed to expected events apply the observed risk at each ESI level in patients aged 18 to 64 years (levels 4 and 5 combined) to the older group, pooled across hospitals, as in the earlier study (Nguyen 2026). Levels 4 and 5 had too few events to estimate; crude ESI 3 counts by band (65 to 74, 75 to 79) are in the Supplement. CIs from 2,000 bootstrap resamples stratified by hospital. The total number of events at 80 years or older is not shown, to protect cells with fewer than 11 events.

**Figure.**
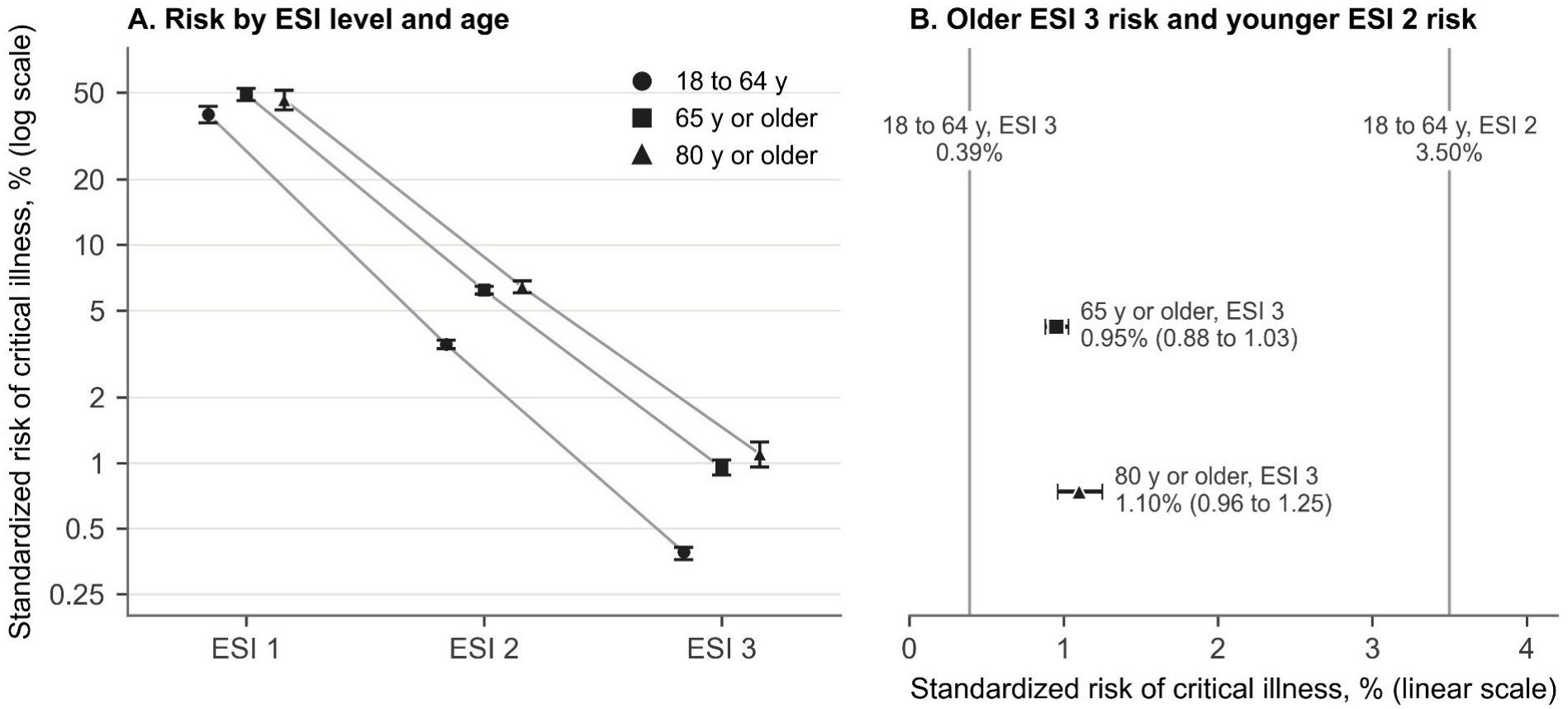
Hospital-standardized risk of critical illness by ESI level and age group. A, Risk at ESI levels 1 to 3 on a logarithmic scale. Points show risks standardized across hospitals, and bars show 95% CIs from 2,000 bootstrap resamples; some CIs are narrower than the marker. Marker shape indicates age group, and lines connect estimates for the same group. B, ESI 3 risk among older patients (65 years or older) and patients aged 80 years or older on a linear scale. Vertical lines mark the risk of younger patients at ESI 3 (0.39%) and at ESI 2 (3.50%). Critical illness was defined as intensive care level of care within 24 hours of arrival or death by the calendar day after ED departure. ESI levels 4 and 5 had too few events to display.

The ESI 3 risk ratio for older versus younger patients ranged from 2.20 to 2.94 among hospitals (Supplement). It was 2.11 among ambulance arrivals and 1.99 among walk-in arrivals. Both are below 2.47: older patients arrived by ambulance more often (Table 1), so arrival mode explains part of the age difference. Other sensitivity analyses of critical illness gave ratios of 2.33 to 2.73 (Supplement).

Older patients had abnormal triage vital signs less often than younger patients at ESI 3 (14.4% vs 20.0%; Table 3). Among ESI 3 patients with normal vital signs, older patients still had the higher risk (0.80% vs 0.28%; risk ratio 2.85; 95% CI 2.51 to 3.26). With abnormal vital signs, the risk ratio was 2.37 (1.95 to 2.82). A stricter definition of normal gave similar results (Table 3).

**Table 3.** Critical illness at ESI 3 by triage vital signs and age group, under two definitions of normal.

| Definition and stratum | Age group | Patients | Events | Share of age group’s ESI 3 patients, % (95% CI) | Standardized risk, % (95% CI) | Risk difference per 1,000 vs 18 to 64, same stratum (95% CI) | Risk ratio vs 18 to 64, same stratum (95% CI) |
|---|---|---|---|---|---|---|---|
| **Primary definition** |  |  |  |  |  |  |  |
| Normal vital signs | 18 to 64 | 156,571 | 430 | 80.0 | 0.28 (0.25 to 0.31) | Reference | Reference |
| Normal vital signs | 65 or older | 50,618 | 449 | 85.6 | 0.80 (0.72 to 0.87) | 5.2 (4.4 to 6.0) | 2.85 (2.51 to 3.26) |
| Normal vital signs | 80 or older | 16,499 | 164 | 86.2 | 0.88 (0.75 to 1.02) | 6.0 (4.7 to 7.4) | 3.17 (2.63 to 3.76) |
| Abnormal vital signs | 18 to 64 | 39,263 | 325 | 20.0 (19.9 to 20.2) | 0.90 (0.80 to 1.00) | Reference | Reference |
| Abnormal vital signs | 65 or older | 8,531 | 194 | 14.4 (14.1 to 14.7) | 2.13 (1.81 to 2.45) | 12.3 (9.0 to 15.5) | 2.37 (1.95 to 2.82) |
| Abnormal vital signs | 80 or older | 2,637 | 77 | 13.8 (13.3 to 14.2) | 2.79 (2.11 to 3.46) | 18.9 (12.1 to 25.8) | 3.10 (2.32 to 3.96) |
| **Strict definition** |  |  |  |  |  |  |  |
| All vital signs normal | 18 to 64 | 153,221 | 404 | 78.4 | 0.27 (0.24 to 0.30) | Reference | Reference |
| All vital signs normal | 65 or older | 49,259 | 421 | 83.5 | 0.77 (0.70 to 0.85) | 5.1 (4.3 to 5.8) | 2.88 (2.53 to 3.31) |
| All vital signs normal | 80 or older | 15,965 | 157 | 83.8 | 0.88 (0.74 to 1.02) | 6.1 (4.6 to 7.6) | 3.28 (2.69 to 3.94) |
| Any abnormal value | 18 to 64 | 42,122 | 349 | 21.6 (21.4 to 21.7) | 0.88 (0.79 to 0.97) | Reference | Reference |
| Any abnormal value | 65 or older | 9,727 | 222 | 16.5 (16.2 to 16.8) | 2.08 (1.79 to 2.37) | 12.0 (8.9 to 15.2) | 2.36 (1.98 to 2.81) |
| Any abnormal value | 80 or older | 3,082 | 84 | 16.2 (15.7 to 16.7) | 2.56 (1.98 to 3.15) | 16.8 (10.9 to 22.7) | 2.91 (2.21 to 3.68) |

Primary definition: vital signs are abnormal with a heart rate above 100 per minute, a respiratory rate above 20 per minute, or an oxygen saturation below 92% (the danger-zone criteria of the ESI handbook, versions 4 and 5). Strict definition: also requires systolic pressure of at least 90 mm Hg, shock index below 1, and temperature of 36.0 to 38.0 °C. Patients with a missing value and no abnormal value are excluded (primary definition: 2,140 aged 18 to 64 and 492 aged 65 or older; strict: 2,631 and 655). Shares of the normal strata are complements of the abnormal shares. Risk differences and risk ratios compare older with younger patients in the same stratum.

The observed-to-expected ratio at 80 years or older was 1.88 (95% CI 1.77 to 2.00), close to the MIMIC-IV-ED study’s 1.96; this met our agreement rule. When expected events were calculated within each hospital, the ratio was 1.79 (1.68 to 1.91).

Younger ESI 2 patients had a risk of 3.50%, more than 3 times the ESI 3 risk of older patients (0.95%) or patients aged 80 years or older (1.10%). Post hoc, standardized deaths per 1,000 ESI 3 patients were 0.1 in younger patients (22 deaths), 1.1 in older patients (72 deaths), and 2.1 at 80 years or older (42 deaths). Younger ESI 2 patients had 1.3 deaths per 1,000. The risk ratio for death, ESI 3 patients aged 80 years or older versus younger ESI 2 patients, was 1.64 (95% CI 1.08 to 2.45). With deaths counted only through 1 day after the arrival date this ratio was 1.33, and through 2 days 1.51; both CIs included 1 (Supplement).

## LIMITATIONS

We did not repeat the MIMIC-IV-ED study exactly: we counted first visits, not every visit, and our death window and outcome definition differed. The ESI level affects how quickly and where a patient is seen, so our estimates describe patients as triaged, not the effect of age. We did not capture why nurses kept ESI 3 for older patients with abnormal vital signs. Intensive care made up 93% of critical illness and depends on bed supply and goals of care. Limits on it at the oldest ages would lower measured risk and may explain why the age difference was larger for death than for intensive care. The outcome reflects illness found during the visit, not harm from waiting. Deaths were few at ESI 3. The primary death window was longer for patients who stayed longer in the ED; a fixed window left the critical illness results unchanged but the death comparison less certain. Vital signs were single first values, without trends, medication effects, or supplemental oxygen. Vital-sign, death-alone and later sensitivity analyses were post hoc. All 5 hospitals share one system’s documentation and training, which may limit generalizability.

Before we set the agreement rule, we had seen outcome counts for older ESI 3 patients in a previous extract of our data, but no observed-to-expected ratio (Supplement).

## DISCUSSION

In this 5-hospital cohort, older adults had a higher risk of critical illness than younger adults at the same ESI level, as two single-hospital studies had found.^9,10^ To our knowledge, this is the first multi-hospital test of that finding. The risk ratio was largest at ESI 3, the level most patients receive. Earlier work asked whether older patients receive the wrong level^3,6,7^; we found a difference in risk at the same level.

One explanation for the higher risk of older patients is that ESI’s vital-sign thresholds were set for younger physiology.^1,8^ Thresholds alone do not explain our results: at ESI 3, the risk of older patients was more than twice that of younger patients even when vital signs were abnormal. Older age appears to add risk that triage vital signs do not show.

The higher risk of older patients was present in every hospital, in ambulance and walk-in arrivals, and in patients with normal vital signs. For critical illness overall, the risk of older ESI 3 patients (0.95%) stayed below that of younger ESI 2 patients (3.50%). Yet in a post hoc comparison, ESI 3 patients aged 80 years or older died at least as often as younger ESI 2 patients (2.1 vs 1.3 deaths per 1,000).

In 2022, US adults aged 65 years or older made about 13 million ED visits triaged at level 3 of 5.^13^ Moving every older ESI 3 patient to ESI 2 is not practical: in our cohort, the ESI 2 group would grow by two thirds (from 93,188 to 152,829), and about 99 in 100 added patients had no critical illness. Three strategies should be tested prospectively: shorter nurse reassessment intervals for older patients waiting at ESI 3, adding a physician’s first impression to the triage vital signs,^14^ and frailty and cognition screening at triage, as expert consensus recommends.^15^ Triage evaluations should report results by age within each ESI level and for each part of the outcome.

## Supporting information

STROBE Checklist

## Data Availability

Patient-level data cannot be shared under the institutional review board approval. Aggregate results are in the article and its supplement, and the analysis code is on the Open Science Framework (https://osf.io/gzjf6).

## Declaration of generative AI and AI-assisted technologies in the manuscript preparation process

An AI assistant (Claude, Anthropic) was used to write the analysis code, draft the analysis plan, and edit the manuscript under the first author’s direction. The authors reviewed all outputs and take responsibility for the content.

## Notes

**Funding:** DUA is supported by the Mount Sinai Biomedical Laureates Award. This work was also supported by the National Center for Advancing Translational Sciences, National Institutes of Health, through Clinical and Translational Science Award UL1TR004419 to the Icahn School of Medicine at Mount Sinai. The funders had no role in the design, conduct, or reporting of the study.

**Conflicts of interest:** DUA and EEA are co-founders of Prompt2Patient, which had no role in this study. XZ and LDR report no conflicts of interest. RAT is an advisor to Vera Health and a co-founder of EquiShift, and reports funding from the National Institutes of Health through subawards from Yale University (ADAPT, CON-80005749; Leveraging Data to Action, GR106255; Yale-METRO, CON-80006367) and New York University/National Institute on Aging (GEAR 1.1, 24-A0-00-1011836). MYABY is the founder and majority shareholder of SmartCareAI Inc and has received no payment from it. DRS reports funding from the Kaiser Permanente Delivery Science Program and the Agency for Healthcare Research and Quality. GNN reports no relevant conflicts of interest. KC reports no conflicts of interest.

**Data sharing statement:** Patient-level data cannot be shared under the institutional review board approval. Aggregate results are in the article and its supplement, and the analysis code is on the Open Science Framework (https://osf.io/gzjf6).

### Competing Interest Statement

DUA and EEA are co-founders of Prompt2Patient, which had no role in this study. XZ and LDR report no conflicts of interest. RAT is an advisor to Vera Health and a co-founder of EquiShift, and reports funding from the National Institutes of Health through subawards from Yale University (ADAPT, CON-80005749; Leveraging Data to Action, GR106255; Yale-METRO, CON-80006367) and New York University/National Institute on Aging (GEAR 1.1, 24-A0-00-1011836). MYABY is the founder and majority shareholder of SmartCareAI Inc and has received no payment from it. DRS reports funding from the Kaiser Permanente Delivery Science Program and the Agency for Healthcare Research and Quality. GNN reports no relevant conflicts of interest. KC reports no conflicts of interest.

### Author Declarations

The Institutional Review Board of the Icahn School of Medicine at Mount Sinai approved this study (STUDY-25-00347) with a waiver of informed consent.

