## Supplementary Appendix for "Risk of Critical Illness in Older and Younger Adults at the Same Emergency Severity Index Level: A 5-Hospital Cohort Study"

Supplementary appendix (web only)

**Prior access to outcome data.** Before the interpretation rules were fixed on 2026-11-14, we had seen outcome counts at ESI 3 for patients aged 65 years or older, from an earlier dataset with a different outcome definition. We had not seen outcomes for younger patients at ESI 2 or any observed to expected ratio.

**Agreement rule for the MIMIC-IV-ED study.** For the observed to expected ratio at 80 years or older: no agreement if the CI includes 1; agreement in size if the CI lies above 1 and the ratio is within a factor of 1.25 of the published 1.96 (1.57 to 2.45); otherwise agreement in direction only. Result: agreement in size (1.88; 1.77 to 2.00). Expected events pooled hospitals and combined levels 4 and 5, as in the MIMIC-IV-ED study. The factor of 1.25 was a judgment set before the analysis, not a formal equivalence margin. The earlier article’s Table 2 gives its ratio without a CI, so the rule compares our ratio and its CI with a published point estimate. Pooling follows the MIMIC-IV-ED study; the pooled ESI 3 ratio at 65 years or older (2.82) exceeds the hospital-standardized risk ratio (2.47) because older patients were more often seen at the highest-risk hospital, so within-hospital ratios are reported below.

**Position index (planned analysis; reported here, not in the main text).** The index places the risk of older ESI 3 patients on a scale from the risk of younger ESI 3 patients (0) to the risk of younger ESI 2 patients (1). It is older ESI 3 risk minus younger ESI 3 risk, divided by younger ESI 2 risk minus younger ESI 3 risk, from hospital-standardized risks. For the primary outcome it was 0.18 (0.16 to 0.21) at 65 years or older and 0.23 (0.18 to 0.28) at 80 years or older. For death alone it was 0.87 (0.59 to 1.27) and 1.70 (1.08 to 2.62) (run 4, below). The index describes mean risk, not single patients. Wording rule, set on 2026-11-14: a CI wholly below 0.33 is “closer to younger patients at ESI 3”; wholly above 0.67, “closer to younger patients at ESI 2”; wholly between, “between the two levels”. Result for the primary outcome: both older groups were closer to younger patients at ESI 3.

**Sensitivity analyses.** We repeated the analysis with a wider outcome window, with a cardiac arrest diagnosis added to the outcome, in each year, and in each hospital (table below). We also repeated it for each part of the outcome and for each arrival mode (run 4, below). After coauthor review, we added a fixed death window, expected events built within each hospital, hospital weights specific to each ESI level, and exclusion of behavioral health complaints and of chest pain complaints (last section). The first four ran with the primary analysis (run 1). The others ran after the primary results were known and are post hoc. The table shows the ESI 3 risk ratio at 65 years or older, the overall observed to expected ratio at 80 years or older, and the position index at 65 years or older (95% CIs from 2,000 resamples).

| Analysis | Risk ratio, ESI 3, 65+ | Observed to expected, 80+ | Position index, 65+ |
| --- | --- | --- | --- |
| Primary | 2.47 (2.21 to 2.76) | 1.88 (1.77 to 2.00) | 0.18 (0.16 to 0.21) |
| Intensive care up to 1 day and death up to 2 days after departure | 2.57 (2.33 to 2.83) | 1.98 (1.87 to 2.10) | 0.21 (0.18 to 0.24) |
| Plus index-visit diagnosis of cardiac arrest (no time stamp) | 2.51 (2.26 to 2.80) | 1.88 (1.77 to 1.99) | 0.19 (0.16 to 0.22) |
| 2022 | 2.42 (2.01 to 2.91) | 1.89 (1.71 to 2.08) | 0.18 (0.13 to 0.22) |

| Analysis | Risk ratio, ESI 3, 65+ | Observed to expected, 80+ | Position index, 65+ |
| --- | --- | --- | --- |
| 2023 | 2.73 (2.25 to 3.28) | 1.85 (1.65 to 2.06) | 0.22 (0.17 to 0.28) |
| 2024 | 2.33 (1.92 to 2.82) | 1.97 (1.77 to 2.18) | 0.15 (0.11 to 0.20) |
| Hospital 1 | 2.20 (1.86 to 2.61) | 1.75 (1.50 to 2.03) | 0.26 (0.19 to 0.34) |
| Hospital 2 | 2.27 (1.81 to 2.84) | 1.69 (1.50 to 1.90) | 0.15 (0.10 to 0.20) |
| Hospital 3 | 2.94 (2.15 to 3.92) | 1.79 (1.57 to 2.04) | 0.19 (0.12 to 0.26) |
| Hospital 4 | 2.66 (1.80 to 3.87) | 1.98 (1.71 to 2.27) | 0.17 (0.09 to 0.26) |
| Hospital 5 | 2.92 (2.27 to 3.70) | 1.85 (1.62 to 2.13) | 0.17 (0.12 to 0.22) |

Within a hospital, the observed to expected ratio uses that hospital’s younger patients as the reference. Hospital 1 had the highest ESI 3 risk in every age group. The next table gives the ESI 3 risk of critical illness within each hospital, by age group (%; 95% CIs from 2,000 resamples).

| Hospital | 18 to 64 years | 65 years or older | 80 years or older |
| --- | --- | --- | --- |
| Hospital 1 | 0.94 (0.83 to 1.06) | 2.07 (1.83 to 2.32) | 2.32 (1.89 to 2.77) |
| Hospital 2 | 0.44 (0.38 to 0.51) | 1.01 (0.84 to 1.18) | 1.09 (0.77 to 1.41) |
| Hospital 3 | 0.22 (0.18 to 0.27) | 0.66 (0.52 to 0.81) | 0.90 (0.62 to 1.20) |
| Hospital 4 | 0.19 (0.15 to 0.24) | 0.50 (0.36 to 0.66) | 0.65 (0.35 to 0.97) |
| Hospital 5 | 0.31 (0.26 to 0.35) | 0.89 (0.73 to 1.06) | 0.97 (0.68 to 1.27) |

**Outcome components.** Of 6,732 events, 6,239 (92.7%) included intensive care within 24 hours and 668 (9.9%) death by the day after ED departure. Intensive care: 3,105, 1,353, 606, and 1,175 events at 18 to 64, 65 to 74, 75 to 79, and 80 years or older; death: 180, 128, 64, and 296. Component-specific ESI 3 contrasts (run 4) follow.

**Analyses added after internal review (run 4).** Descriptive; no interpretation rule was set.

| ESI 3 contrast | Risk ratio, 65+ | Risk ratio, 80+ | Position index, 65+ | Position index, 80+ |
| --- | --- | --- | --- | --- |
| Intensive care within 24 hours only | 2.30 (2.06 to 2.58) | 2.49 (2.11 to 2.91) | 0.16 (0.14 to 0.19) | 0.18 (0.14 to 0.23) |
| Death by the day after ED departure only | 9.97 (6.23 to 16.34) | 18.62 (10.94 to 32.23) | 0.87 (0.59 to 1.27) | 1.70 (1.08 to 2.62) |

| ESI 3 contrast | Risk ratio, 65+ | Risk ratio, 80+ | Position index, 65+ | Position index, 80+ |
| --- | --- | --- | --- | --- |
| Ambulance arrivals, primary outcome | 2.11 (1.84 to 2.44) | 2.10 (1.74 to 2.50) | 0.17 (0.13 to 0.20) | 0.16 (0.12 to 0.21) |
| Walk-in arrivals, primary outcome | 1.99 (1.65 to 2.38) | 2.01 (1.42 to 2.75) | 0.17 (0.12 to 0.23) | 0.18 (0.07 to 0.30) |

Crude ESI 3 events: intensive care 739 of 197,974 (18 to 64), 588 of 59,641 (65 or older), 208 of 19,301 (80 or older); death 22, 72, and 42. Death-only risk difference at ESI 3 against younger ESI 3 patients: 1.0 per 1,000 (0.7 to 1.3) at 65 or older and 2.0 (1.4 to 2.7) at 80 or older.

Abnormal vital signs (crude percentage of patients with complete values), 18 to 64 vs 65 or older: primary definition, ESI 2 31.9% vs 26.0%, ESI 3 20.0% vs 14.4%, ESI 2 and 3 combined 22.7% vs 18.8%; strict definition, ESI 2 34.4% vs 29.8%, ESI 3 21.6% vs 16.5%, combined 24.4% vs 21.5%.

Vital signs in ESI 3 patients with normal vital signs (primary definition), median (IQR), 18 to 64 vs 65 or older: heart rate 81 (72 to 89) vs 78 (69 to 87); respiratory rate 18 (17 to 18) vs 18 (17 to 18); oxygen saturation 99% (98 to 100) vs 98% (97 to 99); systolic pressure 129 (117 to 143) vs 141 (126 to 157); temperature 36.7 °C (36.5 to 37.0) vs 36.7 °C (36.4 to 36.9).

**Setting.** The 5 EDs are urban and belong to one health system: 1 quaternary academic hospital, 2 teaching hospitals, and 2 community hospitals.

**Exclusions.** We used each patient’s first visit in the study period so that each patient counted once. We excluded visits with a chief complaint of cardiac or respiratory arrest because critical illness is evident on arrival in these patients, so the triage level does not affect its recognition. No visit lacked an ESI level.

**Flow.** Before these counts, the extract query unintentionally removed 947 patients (0.2%) with no recorded race or ethnicity (743 younger than 65 years; 204 aged 65 years or older). The query kept only patients with a recorded race line and a recorded ethnicity line. These patients are not in the analysis. 444,898 first visits; excluded 219 charts created in error and 804 chief complaints of cardiac or respiratory arrest; 0 without an ESI level; 443,875 analyzed. Chief complaint was missing for 55,263 patients (12.5%; 11.9% to 12.5% by age band); arrests among them could not be excluded. Vital-sign analyses further excluded ESI 3 patients missing a value: 2,140 aged 18 to 64 and 492 aged 65 or older (primary definition), and 2,631 and 655 (stricter definition).

**Independent count check.** A second analyst (XZ), who did not write the analysis code, applied the outcome and exclusion definitions to the locked dataset and reproduced the cohort size (443,875) and the crude ESI 3 events and patients in all four age bands: 759 of 197,974 (18 to 64 years), 280 of 29,212 (65 to 74), 123 of 11,128 (75 to 79), and 241 of 19,301 (80 or older).

**Bootstrap.** Patients were resampled within hospital, so hospital totals and the standardization weights were fixed across resamples.

**ESI handbook editions.** The fifth edition renamed the danger-zone vital signs “high-risk vital signs” and kept the adult thresholds (heart rate above 100 per minute, respiratory rate above 20 per minute, oxygen saturation below 92%), so the definition applies under either edition.

**Interpretation rules for the vital-sign analyses.** Each rule tests the older versus younger risk ratio within a stratum against a null of no difference. It does not test whether the excess events are spread or concentrated. Shares of excess and position indices within vital-sign strata are counted against all younger ESI 3 patients, so they include the risk of the vital sign itself; we report them descriptively and do not interpret them. In both definitions, a patient with any abnormal value counted as abnormal even if another value was missing, and a patient with no abnormal value and any missing value was excluded. Shares of excess use each hospital’s younger ESI 3 risk as the reference, so they differ slightly from shares implied by the pooled standardized risks. Each simulated-data check below is a single run, shown as an illustration.

**Split by triage vital signs.** A simplified version of a four-stratum split in the 2026-11-14 draft plan, run after the primary results were known, at the request of two internal reviewers (OSF record lists the differences). Primary definition of abnormal vital signs (the ESI handbook danger-zone criteria): heart rate above 100, respiratory rate above 20, or oxygen saturation below 92%, from the first recorded triage values. Plausible ranges: heart rate 20 to 300, respiratory rate 4 to 80, oxygen saturation 50% to 100%; other values were treated as missing. A patient with any abnormal value counted as abnormal even if another value was missing. ESI 3 patients excluded for a missing value: 2,140 aged 18 to 64 and 492 aged 65 or older. Interpretation rule, fixed before the run: if the CI of the older versus younger risk ratio among patients with normal vital signs excludes 1, the higher risk of older patients remains when vital signs are normal; if it includes 1, the higher risk is concentrated among patients with abnormal vital signs. Result: the higher risk remains (2.85; 2.51 to 3.26). Excess events are the events of older patients above the number expected from the risk of younger ESI 3 patients at the same hospital. The code was tested on simulated data with the excess events placed only in patients with abnormal vital signs (estimated ratio with normal vital signs 1.05; 0.85 to 1.26) and spread evenly (true 2.5; estimated 2.71, 2.39 to 3.05).

**Stricter definition of normal vital signs.** Added after run 2 to test the wording “normal vital signs”; its interpretation rule was fixed before it ran. Normal also required systolic pressure of at least 90 mm Hg, a shock index (heart rate divided by systolic pressure) below 1, and temperature of 36.0 to 38.0 °C; these are the flagged high-risk thresholds of the 2026-11-14 draft plan. Temperatures of 77 to 113 were read as Fahrenheit and 25 to 45 as Celsius; at ESI 3, 255,902 were read as Fahrenheit, 158 as Celsius, and 1,555 as invalid. Patients with no abnormal value and any missing value were excluded (2,631 aged 18 to 64; 655 aged 65 or older). Older patients had an abnormal value less often (16.5% vs 21.6%). Risk ratio with all vital signs normal: 2.88 (2.53 to 3.31) at 65 years or older and 3.28 (2.69 to 3.94) at 80 years or older; with any abnormal value, 2.36 (1.98 to 2.81) and 2.91 (2.21 to 3.68). Position index with any abnormal value: 0.53 (0.44 to 0.63) and 0.69 (0.51 to 0.88). Share of older patients’ excess events in patients with all vital signs normal: 53.0% (46.1% to 59.3%). Simulated-data checks: excess events placed only in patients with low blood pressure or fever, estimated ratio with all vital signs normal 0.90 (0.68 to 1.13); excess spread evenly (true 2.5), 2.20 (1.84 to 2.60).

**Outcome detail.** Intensive care was defined by level of care rather than bed location, so patients who received critical care while boarding in the ED were counted.

**Disclosure control.** Cells with fewer than 11 patients or events were suppressed. Table 1 does not show total events by age band, and Table 2 does not show total events at 80 years or older, because subtraction would reveal suppressed cells at ESI 4 and 5.

**Analyses added after coauthor review (run 2026-12-04).** Post hoc, on the locked extract of 2026-10-06. All use the primary cohort (n = 443,875) and 2,000 bootstrap resamples. The run reproduced the primary estimates exactly before each analysis.

| Analysis | 65 years or older | 80 years or older |
| --- | --- | --- |
| Primary, ESI 3 risk ratio | 2.47 (2.21 to 2.76) | 2.86 (2.45 to 3.31) |
| Death window fixed at arrival date + 1 day, primary outcome, ESI 3 risk ratio | 2.40 (2.16 to 2.66) | 2.72 (2.35 to 3.16) |
| Death window fixed at arrival date + 2 days, primary outcome, ESI 3 risk ratio | 2.47 (2.20 to 2.75) | 2.83 (2.42 to 3.28) |
| Death alone, arrival date + 1 day, position index | 0.64 (0.40 to 1.00) | 1.36 (0.75 to 2.22) |
| Death alone, arrival date + 2 days, position index | 0.80 (0.54 to 1.19) | 1.55 (0.99 to 2.35) |
| Observed to expected ratio, expected events built within hospital, all levels | 1.74 (1.66 to 1.82) | 1.79 (1.68 to 1.91) |
| Same, ESI 1 | 1.29 (1.18 to 1.42) | 1.29 (1.15 to 1.45) |
| Same, ESI 2 | 1.76 (1.66 to 1.87) | 1.83 (1.69 to 1.98) |
| Same, ESI 3 | 2.42 (2.16 to 2.69) | 2.78 (2.39 to 3.21) |
| Level-specific hospital weights, ESI 3 risk ratio | 2.47 (2.21 to 2.75) | 2.85 (2.45 to 3.30) |
| Level-specific hospital weights, position index | 0.20 (0.17 to 0.23) | 0.25 (0.20 to 0.30) |
| Level-specific hospital weights, normal vital signs, ESI 3 risk ratio | 2.86 (2.51 to 3.27) | 3.17 (2.64 to 3.76) |
| Without behavioral health complaints (4,268 visits), ESI 3 risk ratio | 2.48 (2.22 to 2.77) | 2.87 (2.47 to 3.39) |
| Same, position index | 0.18 (0.15 to 0.21) | 0.23 (0.18 to 0.28) |
| Without chest pain complaints (24,986 visits), ESI 3 risk ratio | 2.49 (2.23 to 2.79) | 2.91 (2.47 to 3.38) |
| Same, position index | 0.16 (0.14 to 0.19) | 0.21 (0.16 to 0.26) |

Level-specific hospital weights give standardized risks at ESI 1 of 41.7% (older) and 32.0% (younger) and at ESI 2 of 6.03% and 3.39%, close to the crude risks.

Behavioral health complaints were matched by text on the first chief complaint: Psychiatric Evaluation, Requesting Detox, Agitation, Aggressive Behavior, Suicide Attempt, Drug Overdose, Behavioral Problem, Intoxication, and one name with fewer than 11 visits. Chest pain was the single complaint “Chest Pain”.

Intensive care was defined from the level-of-care field of admission, discharge, and transfer events, not from the unit. Among ESI 3 patients with intensive care within 24 hours, it began before ED departure in 329 of 739 (44.5%) aged 18 to 64 years, 244 of 588 (41.5%) aged 65 years or older, and 94 of 208 (45.2%) aged 80 years or older. No departure time was missing. Deaths came from the health record death date.

**Reproduction.** A second analyst rebuilt the outcome in R and reproduced the cohort size and the crude ESI 3 counts by age. A second, separately written script reproduced the 5 main estimates to 6 decimal places. No second analyst reproduced the standardized estimates.

**Death at ESI 3 against death in younger ESI 2 patients (run 2026-12-05).** Post hoc, on the same extract; the run reproduced the ESI 3 death counts first. Rates are hospital-standardized, with 95% CIs from 2,000 resamples within hospital. With the primary death window, 69 of 56,902 ESI 2 patients aged 18 to 64 years died (1.28 per 1,000; 0.99 to 1.62), against 42 of 19,301 ESI 3 patients aged 80 years or older (2.10 per 1,000; 1.47 to 2.80): risk ratio 1.64 (1.08 to 2.45); crude, 1.79 (1.21 to 2.63). For ESI 3 patients aged 65 years or older (72 of 59,641; 1.13 per 1,000; 0.86 to 1.41), the risk ratio against the same younger ESI 2 patients was 0.88 (0.62 to 1.24). With death counted through the arrival date plus 1 day, the ratio at 80 years or older was 1.33 (0.77 to 2.08; 28 and 58 deaths) and at 65 years or older 0.67 (0.44 to 1.00). Through the arrival date plus 2 days, the ratios were 1.51 (0.99 to 2.23; 42 and 71 deaths) and 0.81 (0.58 to 1.18). The ratio at 80 years or older was above 1 with each window, but its CI excluded 1 only with the primary window.
