## Supplementary material for "Risk of Critical Illness in Older and Younger Adults at the Same Emergency Severity Index Level: A 5-Hospital Cohort Study": STROBE Checklist

### STROBE Statement checklist: cohort study

Locations refer to sections of the manuscript (M), title page (TP), tables, figure, and supplementary appendix (S).

Checklist items follow the STROBE Statement for cohort studies (von Elm E, et al. Lancet 2007;370:1453-1457; www.strobe-statement.org), reproduced in brief.

| Section | Item | Recommendation | Location | How it is reported |
| --- | --- | --- | --- | --- |
| Title and abstract | 1a | Indicate the study design with a commonly used term in the title or abstract | Title; Abstract, Methods | Title: “A 5-Hospital Cohort Study”. Abstract: “This retrospective cohort included adults’ first emergency department visits, 2022 to 2024.” |
| | 1b | Provide an informative and balanced summary of what was done and found | Abstract | Structured abstract with the older versus younger comparison at ESI 3, the risk of younger ESI 2 patients, the result with normal vital signs, the observed to expected ratio at 80 years or older, and death rates |
| Introduction: background | 2 | Explain the scientific background and rationale | M, Introduction (Background; Importance) | Heterogeneity of ESI 3; accuracy versus level-specific risk; two prior single-center studies |

| Section | Item | Recommendation | Location | How it is reported |
| --- | --- | --- | --- | --- |
| Objectives | 3 | State specific objectives, including any prespecified hypotheses | M, Goals of This Investigation; Primary Data Analysis | Whether older adults have a higher risk than younger adults at the same ESI level; older ESI 3 risk against younger ESI 2 risk; post hoc, whether the higher risk remains with normal vital signs. The rule for agreement with the earlier study is in Primary Data Analysis. Rules and their dates: S (Agreement rule for the MIMIC-IV-ED study; Position index; Interpretation rules) |
| Methods: study design | 4 | Present key elements of study design early in the paper | M, Study Design and Setting | Retrospective cohort, 5 hospitals, 2022 to 2024 |
| Setting | 5 | Describe the setting, locations, and relevant dates, including periods of recruitment, exposure, follow-up, and data collection | M, Study Design and Setting; Outcomes | Academic health system in New York City; January 2022 through December 2024; outcome windows from ED arrival and departure |
| Participants | 6a | Give eligibility criteria and the sources and methods of selection; describe follow-up methods | M, Selection of Participants; Outcomes | First adult ED visit in the period; exclusions for charts created in error and arrest complaints; outcomes ascertained from the health record |
| | 6b | For matched studies, give matching criteria and number exposed and unexposed | Not applicable | Not a matched design |

| Section | Item | Recommendation | Location | How it is reported |
| --- | --- | --- | --- | --- |
| Variables | 7 | Clearly define all outcomes, exposures, predictors, potential confounders, and effect modifiers | M, Measurements; Outcomes; Primary Data Analysis | Exposure: age band; stratifier: ESI level; outcome: intensive care level of care within 24 hours or death by the calendar day after departure; vital-sign definitions (primary and stricter) |
| Data sources and measurement | 8 | For each variable, give sources and methods of assessment | M, Measurements; Outcomes; Primary Data Analysis; S (ESI handbook editions; Outcome detail) | ESI assigned by the triage nurse; first recorded triage vital signs; electronic health record time stamps |
| Bias | 9 | Describe any efforts to address potential sources of bias | M, Primary Data Analysis; Limitations; S | Site standardization; within-hospital, year, outcome-definition, component, and arrival-mode analyses; disclosure of prior data access and post hoc analyses; a second, separately written script reproduced the main estimates |
| Study size | 10 | Explain how the study size was arrived at | M, Selection of Participants; Characteristics of Study Subjects | First ED visit of every adult in the study period; the exclusions and the 947 patients removed by the extract query are stated |
| Quantitative variables | 11 | Explain how quantitative variables were handled, including groupings | M, Measurements; Outcomes; Primary Data Analysis | Age bands from the earlier study; vital-sign thresholds and plausibility ranges (S) |

| Section | Item | Recommendation | Location | How it is reported |
| --- | --- | --- | --- | --- |
| Statistical methods | 12a | Describe all statistical methods, including those used to control for confounding | M, Primary Data Analysis | Direct site standardization, risk differences and ratios, observed to expected ratios, bootstrap CIs (position index: S); no covariate adjustment, by design (risk as triaged) |
| | 12b | Describe any methods used to examine subgroups and interactions | M, Primary Data Analysis; S | Vital-sign strata; age groups 65 or older and 80 or older; hospitals; years; arrival modes |
| | 12c | Explain how missing data were addressed | M, Selection of Participants; Primary Data Analysis; S (Flow; Interpretation rules) | No first visit lacked an ESI level; patients with a missing vital sign and no abnormal value excluded from vital-sign analyses only, with counts given |
| | 12d | Explain how loss to follow-up was addressed | Limitations | Deaths outside the health record are not observed; stated as a limitation |
| | 12e | Describe any sensitivity analyses | M, Primary Data Analysis; S (Sensitivity analyses; Analyses added after internal review; Analyses added after coauthor review) | Alternative outcome windows, arrest diagnosis, year, hospital, outcome components, arrival mode, fixed death window, expected events built within hospital, level-specific hospital weights, complaint exclusions |
| Results: participants | 13a | Report numbers of individuals at each stage of the study | M, Characteristics of Study Subjects; S (Flow) | 444,898 first visits, 1,023 excluded, 443,875 analyzed |
| | 13b | Give reasons for non-participation at each stage | S (Flow) | Charts created in error (219); arrest chief complaints (804); missing vital signs by analysis |
| | 13c | Consider use of a flow diagram | S (Flow) | Flow reported as text in the supplement |

| Section | Item | Recommendation | Location | How it is reported |
| --- | --- | --- | --- | --- |
| Descriptive data | 14a | Give characteristics of study participants | Table 1 | Sex, hospital, year, arrival mode, ESI level, disposition, by age band |
| | 14b | Indicate the number of participants with missing data for each variable of interest | Table 1; Table 3 footnote; S (Flow) | Missing chief complaint; missing triage vital signs |
| | 14c | Summarise follow-up time | M, Outcomes | Fixed windows: 24 hours from arrival for intensive care; through the calendar day after departure for death |
| Outcome data | 15 | Report numbers of outcome events or summary measures over time | M, Main Results; Table 2; S (Outcome components) | 6,732 events overall; events by ESI level and age group |
| Main results | 16a | Give unadjusted estimates and, if applicable, confounder-adjusted estimates and their precision | M, Main Results; Table 2; Table 3 | Crude counts, crude risks, and site-standardized risks with 95% CIs; reason for no covariate adjustment in Primary Data Analysis |
| | 16b | Report category boundaries when continuous variables were categorized | M, Measurements; Outcomes; Primary Data Analysis | Age band boundaries; vital-sign thresholds |
| | 16c | If relevant, translate estimates of relative risk into absolute risk for a meaningful period | M, Main Results; Discussion; Tables 2 and 3 | Risk differences per 1,000 with 95% CIs |
| Other analyses | 17 | Report other analyses done, such as subgroups, interactions, and sensitivity analyses | M, Main Results; S | Vital-sign strata, arrival modes, outcome components, hospitals, years, outcome definitions, fixed death window, level-specific hospital weights, complaint exclusions |

| Section | Item | Recommendation | Location | How it is reported |
| --- | --- | --- | --- | --- |
| Discussion: key results | 18 | Summarise key results with reference to study objectives | M, Discussion | Higher risk in older adults at each ESI level; agreement with the earlier study; higher risk with normal vital signs; death at 80 years or older at ESI 3 against younger ESI 2 |
| Limitations | 19 | Discuss limitations, including sources of potential bias or imprecision, with direction and magnitude | M, Limitations | Not an exact repeat of the earlier study; estimates describe patients as triaged; reason for ESI 3 with abnormal vital signs not captured; intensive care practice; few deaths at ESI 3; death window; single first vital signs; post hoc analyses; single system; prior data access |
| Interpretation | 20 | Give a cautious overall interpretation considering objectives, limitations, multiplicity, and other evidence | M, Discussion | Composite outcome versus death; a move of every older ESI 3 patient to ESI 2 is rejected; remedies proposed for testing, not adoption |
| Generalisability | 21 | Discuss the generalisability (external validity) of the results | M, Limitations; Discussion | One health system with shared documentation and training; agreement with a single-center study elsewhere |
| Other information: funding | 22 | Give the source of funding and the role of the funders | TP (Funding) | Mount Sinai Biomedical Laureates Award to the first author and NCATS Clinical and Translational Science Award UL1TR004419; the funders had no role in the study |
